# Two practices, two architectures: comparing the social norms that sustain female genital mutilation and child marriage in Uganda

**DOI:** 10.64898/2026.12.22.26371217

**Authors:** Farren Rodrigues, Suruchi Sood, Moses Sembatya, Leonard Bufumbo, Pallen Mugabe, Musa Kimbowa

## Abstract

Female genital mutilation (FGM) and child marriage are widely understood as practices sustained by social norms. But norms are not alike: they differ in which beliefs about others matter and how harshly stepping outside them is punished. Whether the norms underlying the two practices operate in the same way has not been tested directly, because no study has measured how closely choices follow beliefs about others for both practices with the same tools in the same places. We use a 2025 cross-sectional, mixed-methods baseline study from Uganda that did so. It fielded two matched questionnaires, with twin vignettes and identical norm and sanction items, in the five districts where both practices occur (for FGM, mainly Kampala’s practicing communities and the rural east and northeast; FGM n = 1,588; child marriage n = 838), alongside 66 focus group discussions and interviews. The link between beliefs about what other parents would do and the choice for one’s own daughter was far stronger for FGM: a 32-percentage-point difference between believers and non-believers, against 10 points for child marriage (gap +22, 95% CI 11 to 35; interaction p = 0.005). Beliefs about others also outweighed economic position in explaining support, more so for FGM (difference in explained variation +0.23, 95% CI 0.05 to 0.39), although the interval included zero when unstable bootstrap resamples were kept. The perceived costs of stepping away also differed: for FGM they were social (exclusion from community life, being seen as a failed family), whereas for child marriage they leaned toward the material, centering on lost bride wealth and poverty, although the survey difference in material costs was not statistically significant. Contrary to expectations, private dissent was not more common for FGM; instead, more child-marriage respondents privately opposed the practice while believing their community still expected it (8.9% versus 4.9%). Focus groups and interviews reinforced the contrast: FGM was described as a collective event organized into seasonal cohorts and clan duties, while child-marriage discussions turned on debt, school fees, and a daughter as a cost to pass on; in one district, cutting and early marriage formed a single pathway. The findings held up under checks for rare outcomes, alternative outcome measures, and the full 16-district child-marriage sample. Two practices commonly grouped together thus rest on different architectures: FGM behaves like an enforced social convention, child marriage more like a household economic decision under lighter social pressure. Programs should match design to the norm: coordinated, public expectation change for FGM; economic support, paired with targeted norms work where enforcement is present, for child marriage.

## Introduction

Over 230 million girls and women have undergone female genital mutilation (FGM), and about 20% of young women worldwide were married as children [1,2]. An estimated 640 million girls and women alive today were married as children, and at current rates of decline, the practice would not be eliminated for another 300 years [1].

In Uganda, both child marriage and FGM are illegal. Child marriage is prohibited under the Constitution, which sets the minimum age of marriage at eighteen for both women and men [3]. The Prohibition of Female Genital Mutilation Act criminalizes not only FGM but also discriminating against or stigmatizing a girl or family who has not undergone it [4]. FGM is rare nationally: 0.2% of women aged 15–49 report being cut, and about 2% in the Karamoja subregion [5]. However, it is common among the Pokot of Amudat and the Sabiny of the Sebei subregion, and it may also be practiced in Somali communities [6]. In our Amudat focus groups, nine in ten women over 20 were described as affected. Child marriage, in contrast, is widespread nationally: 33% of women aged 20–24 were married before age 18, and 6% before age 15 [5].

Government and donor programs address FGM and child marriage together under Sustainable Development Goal (SDG) target 5.3. In Uganda, the Ministry of Gender, Labour and Social Development leads efforts to address both practices, with support from UNICEF and other local and international partners. Both practices are understood to be sustained by social norms [1,2,7,8]: families act on their perceptions about what others do and expect [9,10]. This diagnosis is broadly supported [11–13], but social norms can differ in which of these perceptions matter, how they are enforced, and how much room households have to decide for themselves. This paper examines whether the norms behind FGM and child marriage in Uganda operate similarly, using data collected with the same measures in the same districts.

### What the norms literature says about FGM

The leading explanation for why FGM persists is that it is sustained by a social norm. In the convention account, families cut their daughters because other families do the same: cutting marks a girl as marriageable, so a family that abandons the practice on its own risks leaving its daughter unmarriageable and its standing diminished [14,15]. Each family’s choice is therefore conditional on what it believes others do, and the practice can persist even where many privately oppose it. Bicchieri [10,16] gives this idea a general form: a social norm holds when people believe both that others follow it (empirical expectations) and that others expect them to follow it (normative expectations), backed by social rewards and sanctions. On this view, whether a norm sustains a practice is judged not from personal attitudes but from beliefs about others. A defining prediction of a convention is that it collapses quickly and almost completely once enough families shift together, as occurred with footbinding in one Chinese county, where prevalence fell from 99% of women in 1889 to zero by 1919 [14].

However, field evidence is mixed. Some studies support a norms account, though not always the marriage-based version of it: in Senegambia, cutting operated as a peer convention enforced by women’s networks and by social exclusion rather than by suitors [12]. In Kenya, women’s cutting decisions clustered within communities, with community norms rather than household wealth explaining most of that clustering [11]. In Sudan, cutting rates across communities were intermediate and continuous rather than all-or-nothing, contradicting the sharp discontinuity that a community coordination norm predicts; the authors concluded that cutting “is not a social coordination norm” [17], and personal attitudes vary widely within communities and can be shifted by entertainment films that dramatize disagreement about cutting within families [18]. The literature thus agrees that beliefs about others matter for FGM but disagrees on how tightly the practice is coordinated and enforced.

### What the norms literature says about child marriage

For child marriage, the weight of evidence points to economic and material drivers. Where families are poor, and grooms pay bride price, a daughter can represent both a cost to be relieved and a source of income, so marrying her early can mean “one less mouth to feed” and a payment received sooner [19,20]. The empirical pattern fits this account. Nationally, women with more than secondary education marry much later than other women (median age at first marriage among women aged 25–49: 24.6 years, against 18.5 years with primary education [5]), and data from fifteen countries show that each additional year of secondary school is associated with roughly a six-percentage-point lower likelihood of marrying as a child [19].

Program evidence points the same way: reviews find that supporting girls’ schooling through cash or in-kind transfers is an evidence-based approach to delaying marriage (positive in 8 of 10 higher-quality studies), whereas unconditional cash aimed only at poverty relief shows no effect and multicomponent programs rarely succeed (positive in 1 of 8 higher-quality studies) [21]. Field trials in Ethiopia and Malawi delayed marriage largely through economic support [22,23].

However, whether economics is the whole story or whether social norms also play an independent role remains debated. Child marriage is also norm-dependent: where early marriage is expected and refusing it is socially costly, it functions as a social norm that change strategies must target [7]. Normative pressure around girls’ sexuality, pregnancy outside marriage, and family honor is also well documented [13,24]. The unsettled question is which of these is doing the work in a given place. Bicchieri et al. [7] caution that “not all collective practices are social norms“: child marriage may instead be a rational response to economic constraint, and only diagnosis can tell the two apart: measuring whether choices depend on beliefs about others, not simply on how common the practice is. This distinction matters in practice, because it determines whether the appropriate lever is coordinated norm change or economic and educational support. This is the question this study is designed to answer.

### Same diagnosis, same setting, different workings?

The two practices are similar: both occur in the same Ugandan districts and families, involve marriage and bride wealth, affect pubescent girls, are illegal and largely hidden, and sometimes occur in sequence, with FGM signaling a girl’s readiness to marry. A comparison is only meaningful within this shared context.

Given a shared diagnosis (that norms sustain both), the real question is how those norms operate: are the two practices equally conditional on beliefs about others, enforced by the same kinds of punishment, and tied to the same degree to economic position? If they operate the same way, one program design can serve both; if not, the designs should differ, and that difference should be measurable.

To our knowledge, the only prior study to compare the two practices directly, Cloward’s [24] mixed-methods research among Maasai and Samburu communities in Kenya, finds an asymmetry in empirical data. For FGM she finds a wide gap between attitudes and behavior, with many parents who say cutting should stop nonetheless cutting, or intending to cut, their daughters, the signature of a norm enforced by direct social sanction. For early marriage the gap is much narrower: behavior tracks stated personal attitudes more closely, and she attributes the residual divergence to economic pressure rather than social enforcement, concluding that early marriage “is rarely a local norm for which compliance is enforced by direct social sanctioning” [24]. These findings remain suggestive rather than conclusive, however, because they infer the mechanism (how tightly behavior is coupled to perceptions about others) rather than measuring it directly. The present study builds on Cloward’s comparison but measures that mechanism directly, using matched vignettes and identical norm and sanction items in the same communities. The hypotheses below set out what we expected to find.

### The present study

A 2025 Uganda baseline addressed both practices using parallel questionnaires, one for each practice, allowing direct comparison of norms and sanction items. Following the measurement literature, both questionnaires captured norms on four dimensions: what others do (descriptive expectations), what others expect (injunctive expectations), the social costs of stepping away from the practice (sanctions), and the gains from complying (rewards) [8]. Both questionnaires were fielded in five districts where the practices coexist, along with focus group discussions (FGDs) and in-depth interviews (IDIs) in the communities. Other analyses of this baseline examined, separately for each practice, which norms and attitudes were associated with support for abandoning it, and how the two practices are linked in four districts (Rodrigues F, unpublished doctoral dissertation, Johns Hopkins University, 2026). Those analyses did not use the vignette decisions, which are the focus here.

### Research questions and hypotheses

While both practices are plausibly normative, the key question is whether the same norms, enforced in the same way, apply to both. From the literature, we derived four hypotheses. If FGM is a strict coordination norm and child marriage is a household decision made under economic pressure with lighter enforcement, four patterns should follow.

**H1 (coupling).** The link between perceptions about others’ actions or expectations and personal choices will be stronger for FGM than for child marriage. In the models, this appears as a positive practice-by-norm difference.

**H2 (sanctions).** The perceived costs of noncompliance will be social for FGM (exclusion, lost prospects, standing) and material for child marriage (poverty, lost income).

**H3 (drivers).** Whereas H1 asks how closely choices follow perceptions of others, H3 asks whether those perceptions or economic position better explain support. Perceptions about what others do and expect will influence support for FGM more than economic status, whereas economic factors will be more significant for child marriage.

**H4 (misperception; exploratory).** FGM coordination norms can persist despite private dissent, because people conform in public under social pressure. If FGM is the stronger coordination norm, private opposition among people who believe their community favors the practice should be more common for FGM than for child marriage.

The qualitative strand explored the same constructs as the hypotheses (expectations about others, the costs of stepping away, economic drivers, and private dissent) while remaining open to themes outside them.

## Materials and methods

### Design and setting

Data come from a 2025 study on social norms around FGM and marriage in Uganda, conducted by the Johns Hopkins Center for Communication Programs and collected by IDEAS, a Ugandan research agency. The child marriage survey covered 16 districts (n = 3,147), while the FGM survey focused on five districts with high FGM prevalence: Kampala, Amudat, Tororo, Kapchorwa, and Kween (n = 1,588). The main sample includes respondents from five districts where both surveys were conducted, totaling 2,426 (FGM 1,588; child marriage 838). Restricting the main sample to these districts means both arms come from the same places; the full 16-district sample serves as a robustness check. Districts were selected purposively with UNICEF and government partners; in Kampala, data were collected in the zones of Kawempe Division with the highest concentrations of refugee populations. Within each sub-county, local council leaders divided villages into clusters of no more than 20 households. In each cluster, the first household was selected at random and later households by the left-hand rule; in each household, one primary respondent was selected at random, and up to two other household decision-makers were also interviewed. The sample size was calculated with the difference method, assuming a baseline proportion of 50%, a 10% change, 90% power, an alpha of 0.05, and a design effect of 2. Data were collected between June and July 2025. Further details of the baseline design are in an unpublished doctoral dissertation (Rodrigues F, Johns Hopkins University, 2026).

### Participants, consent, and ethics

Survey respondents included adolescent girls and boys aged 15–17, caregivers, household heads, and community members. Consent and interviews were conducted in ten languages. Written consent was not obtained because of the sensitivity of the topics and low literacy; consent was oral, and all three review boards named below approved this procedure. The data collector signed the consent form to document each oral consent, and each respondent and participant received a postcard with IRB contact information and resources. Adults provided oral consent. For adolescents aged 15–17, a parent or guardian gave oral consent and the adolescent gave oral assent; no adolescent was enrolled without assent. Under Ugandan law, married adolescents could consent for themselves, and the review boards approved this procedure. The study was approved by the Johns Hopkins Bloomberg School of Public Health Institutional Review Board (IRB No. 00030424), the Makerere University School of Health Sciences Institutional Review Board (2025-898), and the Uganda National Council for Science and Technology (SS3765ES). In each district, data collectors fluent in the local language were trained together and developed a multilingual glossary of culturally appropriate wording, rather than direct translations of legal or advocacy terms. Interviews were conducted privately.

Qualitative participants were purposively selected: field teams collaborated with district community development officers and local council leaders to identify communities for each practice and to invite eligible adults and adolescents. Field teams conducted separate FGDs in each district with groups of young women (15–24), women (25–49), and female and male household heads, grouped by sex and age for open discussion. IDIs involved cultural leaders, teachers, health workers, local officials, and community organization staff. Field teams conducted discussions in local languages, audio-recorded them, and transcribed and translated them into English. Interviewers had at least a high-school education, completed five days of training and a refresher before fieldwork, and were matched to participants by gender where possible. Interviews and discussions lasted about 90 minutes and took place in a private location chosen by participants. Transcripts were audited individually. The material included 66 documents: 9 FGDs and 31 IDIs on FGM across Amudat, Tororo, and Kampala, and for child marriage, 23 FGDs and 3 IDIs across five districts plus Yumbe and Kasese. Kween FGM interview transcripts lacked responses and were excluded; this is noted as a limitation.

### Inclusivity in global research

Additional information regarding the ethical, cultural, and scientific considerations specific to inclusivity in global research is included in the Supporting Information (S1 Checklist).

### Measures

Measuring social norms involves four question types: descriptive (how many do X), injunctive (what others expect), sanctions (consequences of noncompliance), and rewards (gains from compliance) [8,25], consistent with the broader literature on defining and measuring norms [26,27]. Each has weaknesses: direct questions about unlawful acts may elicit socially desirable responses [28], and perceptions are shaped by the behavior of specific others, summary information about the group, and institutional signals [29]. Abstract “out of 10” questions can miss the influence of expectations about actual, specific others.

Vignettes address both problems and have a long research record on sensitive topics [30–32]. A short story about a typical family facing the decision lets respondents reason about a concrete case, so that all norm questions refer to the same decision [16]. The two questionnaires had identical structure, item wording, and response options, differing only in the practice name and the details of each vignette story. Each focused on a vignette of a girl living with her parents and attending school, with a relative urging her parents to cut her (FGM) or to marry her soon (child marriage), and her parents disagreeing about what to do. All norm questions relate to this story.

#### Personal support (outcome)

The question asks: “If you were in [the girl’s] parents’ situation, what would you decide for your daughter?” (would cut/marry her = 1; would not = 0). We chose this item because a decision framed within a story reduces impression management compared with a direct opinion question [16,30]. Two secondary outcome measures were also used: “Do you think that [the practice] should continue or be abandoned?” (continue = 1), and “Rate your opposition or support for continuing [the practice]” on a 1–5 scale (1 = oppose; 5 = support).

#### Descriptive norm (what others do)

“What would most parents in this situation do?” (most would cut/marry = 1; most would not = 0). A secondary measure asked respondents to estimate how common the practice is: “Using a scale from 1 to 10, how many girls in your community have undergone FGM or been married before 18?” The two measures differ: the first asks what parents would do, the second asks for an estimate of community prevalence.

#### Injunctive norm (what others expect)

“What would [the girl’s] aunt and other parents in the community expect [her] parents to do in this situation?” (expect cut/marriage = 1). A secondary measure asked: “Do you think your community expects you to continue or abandon [the practice]?” (continue = 1). Questionnaires drew on the multi-level, socio-ecological framing of McLeroy et al. [33]: items assessing support for the practice from family, friends, peers, community, and society, layer by layer.

#### Perceived costs of abandoning (H2)

Two questions addressed costs, providing lists from which respondents could select multiple answers: “What are the social sanctions (punishments) of abandoning [the practice]?” and “What are the social risks?” Responses were sorted into social-coordination costs (e.g., reduced marriage prospects, exclusion, bad reputation) and material costs (e.g., poverty, fewer future jobs). We analyzed how often each cost was named. The questionnaires also asked about the rewards of abandoning (for example, avoiding pain and health risks). Both theories we draw on hold that what keeps a norm in place is the social cost of breaking it, not the reward of following it: Mackie’s convention account turns on the penalty a lone family pays in the marriage market [14,15], and Bicchieri’s account makes the norm conditional on believing that others will disapprove of noncompliance [10]; therefore, we used only the punishment items.

**Economic position (H3) uses three measures:** a household asset index, education level, and primary income from farming. The asset index, built from seven dwelling indicators, captures 44.9% of their variation and is a standard wealth measure that excludes income data [34].

#### Personal attitude scales

We built two multi-item scales. The resistance scale averages respondents’ confidence (1–5) that the vignette daughter would not be cut or married across ten pressure situations (Cronbach’s alpha = 0.95 FGM; 0.93 child marriage). The justification scale averages agreement (1–5) with eight reasons given for the practice (alpha = 0.86; 0.73). Both are reported descriptively in the Results. Reliability could be tested only for these multi-item scales, not for single vignette questions. The H1, H2, and H4 models control for gender, age, marital status, religion, education, asset index, respondent type, and district, because these vary across survey arms and could affect support for the practice. Gender was recorded as male or female (questionnaire item B.1), and ethnicity was self-reported (B.8, “What is your ethnicity?”); for the ethnicity-adjusted robustness models, the four largest named groups (Sabiny, Pokot, Iteso, Jopadhola) were kept and all others, including responses recorded as “Other,” were pooled. The H3 models use a reduced set of controls (gender and age), because only 18 child marriage respondents supported the practice, too few to estimate the full set of controls.

### Quantitative analysis

In one section of the FGM survey data, response codes were mislabeled; we verified one item from that section and excluded the remaining items. Of the 4,735 respondents in the merged file, 2,426 were in the five overlap districts; 2,342 answered the vignette decision; and 2,173 had complete covariates and were included in the H1 models. The H2 models used 2,406 (the cost items had fewer gaps); the H3 models used 1,722 respondents (1,113 FGM; 609 child marriage) with complete data on the four norm measures (descriptive and injunctive vignette items, the 1–10 prevalence estimate, and perceived community expectation) and three economic measures.

**H1** asks whether the choice to cut or marry off a daughter is more closely tied to perceived norms for FGM than for child marriage. We fit pooled logistic models of the vignette decision with the perceived norm, each of the two practices, their interaction, and the covariates. For each arm, we estimated how much more likely respondents were to choose the practice for their own daughter if they believed most parents would do so than if they did not. We report H1 in percentage points because odds ratios, including interaction odds ratios, are not comparable across groups [35]; the log-odds interaction is reported alongside. Standard errors account for households with more than one respondent, and confidence intervals are based on 1,000 household resamples; resamples in which the model could not be estimated were skipped, and the number used is reported with each result.

**H2** asked whether people named different costs of abandoning the two practices. The two primary tests compared the share of social-coordination costs and the share of material costs named for each practice. For the ten individual items, the Holm correction held the familywise Type I error rate at 5%.

**H3** asked whether support is more closely tied to perceptions about what others do and expect or to economic position. We used a Shapley decomposition: the explained variation (pseudo-R²) in support is divided between a norms block (the four norm measures) and an economic block (assets, education level, and income from farming). The method enters each block into the model in every possible order and averages what it adds each time, so neither block gets extra credit for being entered first. We then tested whether the norms-minus-economics gap was larger for FGM than for child marriage. Resamples in which any model failed to converge or showed separation (a predictor that perfectly predicts the outcome, or a coefficient larger than 15 in absolute value) were skipped; as a sensitivity check, we also report the interval with all resamples kept.

**H4** asks how many privately oppose a practice they believe their community expects. We count those who would not cut or marry off their daughter but say their community expects the practice to continue, then compare the groups using the same covariates.

**Robustness checks** tested whether the results depend on a single measure or method. The main analysis was rerun in various ways: using different outcome and norm measures; restricting the sample to decision-makers; analyzing across 16 districts; imputing missing data; clustering standard errors at the village level; using Firth logistic regression for rare outcomes [36,37]; including and excluding ethnicity; estimating simpler linear models for H3; and conducting a district-level test. Results of the H1 checks are in S1 Table; the H3 linear models are reported in the Results. Full results for the main models are in S2 Table. All analyses were scripted in Stata 17 (StataCorp, College Station, TX, USA).

### Qualitative analysis

Transcripts were coded using a framework mirroring survey constructs: descriptive expectations, injunctive expectations and sanctions, marriageability and bride price, economic drivers, interdependence of decisions, private dissent, religion and tradition, and the law, while allowing additional themes to emerge inductively. Text was extracted from the source files with Claude (Opus 5.5, Anthropic; accessed September 2026). All quotes were then checked by hand against the original files. One analyst led coding and maintained an audit trail; the absence of a second coder is a noted limitation. Integration occurred at the methods level, because the qualitative coding framework mirrored the survey constructs, and at the interpretation and reporting level, through a narrative that weaves the two strands together and a joint display [38]. The results are organized by hypothesis: for each, the survey result is followed by the qualitative findings on the same construct and a statement of how the two fit, using the categories of confirmation, expansion, and discordance [38]. Qualitative findings that fell outside the hypotheses are reported separately, and a summary joint display closes the Results section.

### Use of AI tools

We used an AI assistant (Claude Opus 5.5, Anthropic; accessed September 2026) for four tasks: processing and recoding the survey data files, checking Stata code, extracting text from the qualitative transcripts, and editing the manuscript text. The authors specified and verified all analyses, checked all quotes by hand against the source transcripts, and reviewed and edited all text and take full responsibility for the content.

## Results

Results are organized by hypothesis. For each, we report the survey result, then the qualitative findings on the same construct, and then how the two fit. A final subsection reports qualitative findings that fall outside the hypotheses. The two sets of transcripts differ in who was interviewed: FGM transcripts are mainly interviews with leaders and officials, who discussed clans and ceremonies, whereas child marriage transcripts are mostly community group discussions, which focused on money. Side-by-side comparisons of the transcripts should be read with this in mind.

### Sample

Table 1 describes the two arms. The arms differed in composition: the FGM arm was more Muslim (51% vs 19%), less educated (36% vs 17% with no schooling), and more male than the child marriage arm. All demographic differences in Table 1 were statistically significant (p < 0.001), and the models adjust for them and for district. Perceived norms were far more common than open support. About one in five respondents believed most parents would cut or marry (21.9% FGM vs 17.0% child marriage; a small but significant difference, p = 0.005), and slightly more believed others expect the practice (24.2% vs 21.8%, p = 0.20). Open support for either practice was rare: 5.6% (FGM) and 2.7% (child marriage) said they would cut or marry off the vignette daughter (p = 0.001 for the arm difference).

**Table 1.** Sample characteristics by practice arm, five overlap districts (Kampala, Amudat, Tororo, Kapchorwa, Kween)

|  | **Characteristic** | **FGM arm** | **CM arm** | **p-value** |
|---|---|---|---|---|
| N |  | 1,588 | 838 |  |
| Demographics | Female, % | 66.8 | 75.9 | <0.001 |
|  | Age, mean (SD) | 28.2 (8.9) | 29.5 (9.0) | <0.001 |
|  | Married/cohabiting, % | 47.8 | 55.1 | <0.001 |
| Education | No formal education, % | 36.2 | 17.2 | <0.001 |
|  | Primary, % | 33.8 | 28.8 |  |
|  | Secondary, % | 27.0 | 42.3 |  |
|  | Post-secondary, % | 3.1 | 11.6 |  |
| Respondent type | Adolescent girl, % | 11.4 | 12.6 | <0.001 |
|  | Adolescent boy, % | 8.5 | 5.4 |  |
|  | Female caregiver, % | 28.1 | 24.5 |  |
|  | Male caregiver, % | 7.6 | 7.4 |  |
|  | Female household head, % | 17.4 | 26.4 |  |
|  | Male household head, % | 14.0 | 9.1 |  |
|  | Female influential, % | 9.8 | 12.4 |  |
|  | Male influential, % | 3.0 | 2.3 |  |
| District | Kampala, % | 48.6 | 44.0 | <0.001 |
|  | Amudat, % | 17.8 | 15.0 |  |
|  | Tororo, % | 15.7 | 22.1 |  |
|  | Kapchorwa, % | 11.6 | 10.0 |  |
|  | Kween, % | 6.4 | 8.8 |  |
| Religion | Muslim, % | 51.3 | 18.7 | <0.001 |
|  | Catholic, % | 19.6 | 26.1 |  |
|  | Protestant/Pentecostal/other Christian, % | 28.7 | 54.7 |  |
| Household | Asset index, mean (SD) | 0.4 (2.0) | 0.6 (1.8) | <0.001 |
| Key measures (descriptive only) | Personal support: would marry/cut (E.13), % | 5.6 | 2.7 | 0.001 |
|  | Descriptive norm: most parents would (E.1), % | 21.9 | 17.0 | 0.005 |
|  | Injunctive norm: others expect it (E.2), % | 24.2 | 21.8 | 0.20 |
|  | Perceived prevalence among girls (K.1, 1–10), mean (SD) | 3.1 (3.1) | 4.0 (3.2) | <0.001 |
|  | Aware of law (G.1), % | 32.4 | 49.4 | <0.001 |
|  | Resistance scale (1–5), mean (SD) | 4.8 (0.5) | 4.8 (0.4) | 0.034 |
|  | Pro-practice justifications (1–5), mean (SD) | 1.8 (1.0) | 1.5 (0.6) | <0.001 |

*Notes. CM = child marriage. Unweighted; don’t-know/declined excluded from item denominators. p-value from chi-square (categorical) or Welch t-test (means). Influential includes community social network members, as in the models. Religion: other or none (0.4% FGM; 0.5% CM) not shown.*

### H1: norm perceptions predict FGM choices far more strongly

For FGM respondents who perceived that most parents would cut their daughter, the adjusted predicted probability of cutting their own daughter was 32.3%, compared with 0.5% for those who did not hold this belief: a difference of 31.8 percentage points. For child marriage, the same belief made a smaller difference: 11.0% versus 1.1%, or 9.9 points. The adjusted difference between these two gaps, which is the H1 test, was +21.8 points (95% CI 10.6 to 34.6; p < 0.001). Put simply, the belief about other parents mattered about three times as much for FGM. The interaction on the log-odds scale agrees (2.20, p = 0.005). Table 2 and Fig 1 show the results.

**Fig 1.**
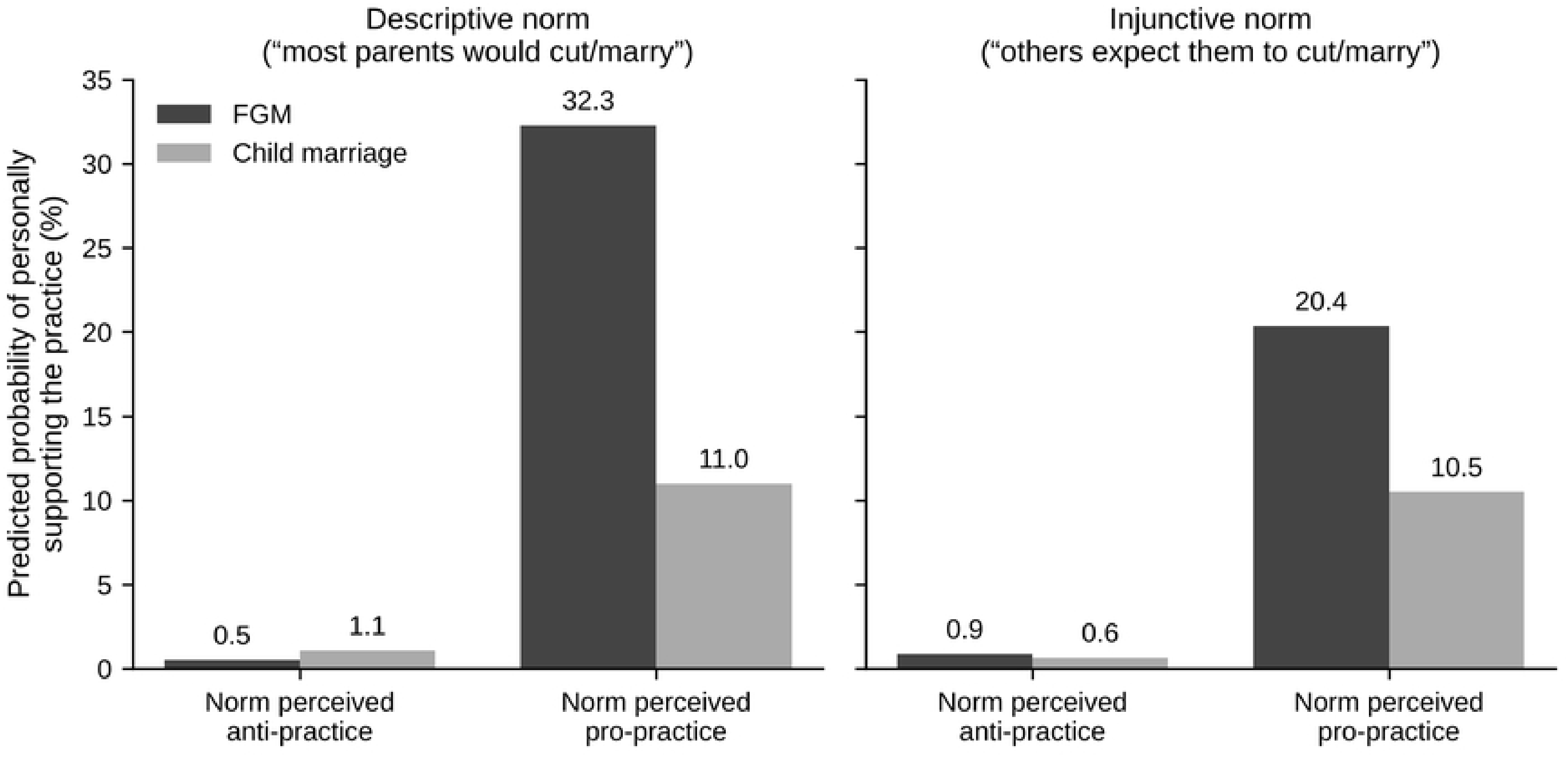
Norm–choice coupling by practice (adjusted predictions, five overlap districts). Predicted probability of choosing the practice for one’s own daughter, by perceived norm and practice. Left: descriptive norm (“most parents would cut/marry”). Right: injunctive norm (“others expect them to cut/marry”). Estimates from the Table 2 models.

**Table 2.** H1: effect of perceived norms on personal support for the practice (vignette decision), by arm.

| **Norm measure** | **AME, FGM** | **AME, CM** | **Difference, FGM − CM [95% CI]** | **p-value** |
|---|---|---|---|---|
| Descriptive: “What would most parents in this situation do?” | +31.8 pp | +9.9 pp | +21.8 [+10.6, +34.6] | <0.001 |
| Injunctive: “What would [the girl's] aunt and other parents in the community expect [her] parents to do in this situation?” | +19.5 pp | +9.8 pp | +9.6 [+1.6, +17.4] | 0.006 |

*Notes. AME = average marginal effect: the percentage-point change in the probability of choosing the practice for one’s own daughter when the perceived norm is pro- rather than anti-practice. Difference = AME (FGM) − AME (CM). Pooled logistic models with a practice × norm interaction, adjusted for the covariates listed in the Methods; standard errors clustered by household. 95% CIs for the difference are percentiles from 1,000 household resamples (718 descriptive and 729 injunctive could be estimated); p-values for the difference are from the delta method. n = 2,173 (descriptive) and 2,172 (injunctive). Log-odds interaction: descriptive 2.20 (SE 0.78, p = 0.005); injunctive 0.52 (SE 0.78, p = 0.50). The two tests can disagree, as in the injunctive row.*

Two points help interpret these results. First, choosing the practice was rare: 5.6% in the FGM arm and 2.7% in the child marriage arm. When an outcome is this rare, percentage-point gaps are squeezed toward zero. We therefore also report the interaction, which compares the steepness of the perception–choice link in the two arms on the log-odds scale. It asks the same question (is the link stronger for FGM than for child marriage?) and gives the same answer (p = 0.005). Because log-odds estimates can also be unstable when cases are few, we checked this result with Firth’s penalized regression. Second, the difference between the practices is clear for the descriptive norm (what most parents would do) but weaker for the injunctive norm (what relatives and the community expect). Believing that others expect the practice was linked to more support in both arms (+19.5 points for FGM; +9.8 points for child marriage). The difference between the arms (+9.6 points) was significant on the percentage-point scale (p = 0.006) but not on the log-odds scale (interaction 0.52, p = 0.50). The clearest difference between the practices is therefore in how closely choices follow descriptive norms (perceptions about what others do).

The H1 result held under checks for rare outcomes and for the ethnic makeup of the arms. Only 101 respondents in the H1 models would cut or marry off their own daughter (21 in the child marriage arm), so we re-fit the main model with Firth’s penalized regression, a method designed for rare outcomes. The result barely changed (interaction 2.11, p = 0.002; difference +21.5 points), including when we added ethnicity, which the standard model cannot estimate alongside district (2.09, p = 0.002; +20.6 points). The difference between the practices also remained statistically significant with the two alternative outcomes, the full 16-district sample, imputed data, and village-level clustering (S1 Table). Among decision-makers alone, the difference remained (+17.4 points, p = 0.007), although the log-odds interaction did not reach significance (p = 0.073). A district-level test had too little power to be informative (p = 0.30).

One check qualified the result. When we measured the descriptive norm as a 1-to-10 count of girls in the community instead of the vignette question, the difference between the practices was no longer statistically significant (p = 0.18). Choices may follow concrete expectations about parents like oneself rather than population counts, but the finding also depends on which of two measures of the same idea is used, so we treat it as a caution about measurement rather than a firm finding.

The transcripts show the same contrast. FGM was described as a collective event in Amudat, Tororo, and Kampala: organized into seasonal cohorts, part of clan duties, and linked to marriage.

> *“When they see age mates of Chebet are preparing for FGM. It is done in specific seasons, so the parents of Chebet will also decide that their girl goes through the same.”* (man, household head, FGD, Tororo)

> *“You can’t be the only child of your family who is not circumcised when the whole, the entire community, your friends, your neighbors’ children are circumcised.”* (senior woman teacher, IDI, Amudat)

Child marriage decisions, by contrast, were described as belonging to the household. In Tororo and Kasese, participants also described marriages that began through elopement or pregnancy. Participants also stated that girls sometimes ask to be cut, but a girl who asks joins an event organized by adults, whereas elopement bypasses adults altogether. The two strands agree (confirmation), and the transcripts add the mechanism (expansion): FGM is coordinated through cutting cohorts and clans, whereas child marriage decisions stay with households or with girls themselves.

### H2: different costs of abandoning

Respondents named different costs of abandoning the two practices. Social costs made up a larger share of the costs named for FGM (13.7% versus 10.6%, p = 0.029). Material costs made up a slightly larger share for child marriage (3.2% versus 2.0%), but this difference was not significant (p = 0.071). The largest single difference was exclusion from the community, named about twice as often for FGM (22.3% versus 11.5%; Holm p = 0.001). Poverty was named more often for child marriage (4.5% versus 2.7%), but not significantly (Holm p = 0.152). H2 was therefore supported for social costs; the difference in material costs ran in the expected direction but was not significant. Table 3 shows all comparisons.

**Table 3.** H2: perceived costs of abandoning the practice, by arm.

| **Cost named** | **FGM** | **CM** | **Adj. diff.** | **p** |
|---|---|---|---|---|
| Coordination set (8 items, share) | 13.7% | 10.6% | +3.5 pp | 0.029† |
| Material set (2 items, share) | 2.0% | 3.2% | −1.6 pp | 0.071† |
| Exclusion from community | 22.3% | 11.5% | +11.8 pp | 0.001 |
| Lack of marriage prospects | 18.4% | 11.8% | +5.8 pp | 0.101 |
| Girl's bad reputation | 15.7% | 12.7% | +4.3 pp | 0.152 |
| Family bad reputation | 15.8% | 13.9% | +1.9 pp | 1.00 |
| Poverty | 2.7% | 4.5% | −3.1 pp | 0.152 |
| Fewer job opportunities | 1.3% | 1.9% | −0.5 pp | 1.00 |

*Notes. CM = child marriage. Respondents could name more than one cost. Shares are unadjusted; differences are adjusted (average marginal effect of practice from covariate-adjusted logistic models); n = 2,406. † Primary H2 tests: adjusted difference and p from covariate-adjusted, cluster-robust linear models (not Holm-corrected). All other p-values are Holm-corrected across the ten items (six shown).*

The transcripts describe the costs of not cutting as concrete and falling on the whole family, consistent with the survey’s exclusion result.

> *“She will even be not allowed to milk. She will not be allowed to climb the granary.”* (district community development officer, IDI, Amudat)

> *“They will regard the family as a failed family… you are not fit even to hold any public office in the community.”* (village health team coordinator, IDI, Amudat)

Being uncut also lowers the bride price a girl’s family can expect:

> *“For example when a girl is circumcised and that one who is not, the other one could be in 20 heads of cattle and this one maybe 4 heads.”* (Sabiny cultural leader, IDI, Tororo)

Asked what happens to families who do not marry off their daughters early, child marriage groups said that nothing happens; the only cost is the dowry not received.

> *“All the members agreed that there is nothing that happens to someone who abandons early/child marriage.”* (facilitator note, women 25–49 FGD, Amudat)

The strands agree on the type of cost (confirmation). The transcripts also show that “lost marriage prospects” meant different things for the two practices (expansion). For FGM, it was a family cost in a marriage market (uncut girls are rejected and fetch a lower bride price); for child marriage, it concerned the girl’s own timing (“she will be considered second hand”).

### H3: what explains support

Here, support means saying you would cut or marry off your own daughter in response to the vignette. H3 asks which is more closely tied to that choice: perceptions about what others do and expect, or a family’s economic position. In both arms, perceptions about others explained more than economic position, but the gap was much wider for FGM (Table 4). For FGM, the norms block contributed 0.399 of the explained variation (pseudo-R²) and the economic block 0.051. For child marriage, the two were closer: 0.235 and 0.114. The norms-minus-economics gap was larger for FGM by 0.226 (95% CI 0.051 to 0.388; p = 0.007; 828 of 1,000 household resamples could be estimated), supporting the main prediction of H3. When all resamples were kept, including those with unstable models, the interval was wider and included zero (−0.023 to 0.397), so this result should be read with some caution. The second part of H3 was not supported: even for child marriage, norm perceptions explained more than economic position. Because only 18 child marriage respondents supported the practice, we repeated the analysis with linear regression, which is more stable when an outcome is this rare. The result was the same: the gap was much larger for FGM than for child marriage (0.29 versus 0.07).

**Table 4.** H3: contribution of the norms block and the economic block to explained variation (pseudo-R²) in personal support (Shapley decomposition)

| **Arm** | **Norms block** | **Economic block** | **Total pseudo-R<sup>2</sup>** | **Norms − Econ** |
|---|---|---|---|---|
| FGM (n = 1,113; 63 events) | 0.399 | 0.051 | 0.511 | +0.348 |
| CM (n = 609; 18 events) | 0.235 | 0.114 | 0.369 | +0.122 |

*Notes. Norms block: the four norm-perception measures (descriptive and injunctive vignette items, prevalence estimate, and community expectation). Economic block: asset index, education, and farm income. Controls: gender and age; district was omitted because there were too few child marriage events. FGM − CM difference in (norms − economics): +0.226 (95% CI 0.051 to 0.388; p = 0.007; 828 of 1,000 household resamples could be estimated; with all 1,000 resamples, −0.023 to 0.397).*

In the transcripts, child marriage discussions focused on money: bride price as income, debt, school fees, and the daughter as a family cost to pass on.

> *“Some parents also send their children into marriage because of the debts and loans, so to get money, they send their children into marriage in exchange for money.”* (man, household head, FGD, Tororo)

> *“Poverty has robbed us of our dignity as girls. Many people expect that because this is a short cut to wealth accumulation, many would give in their daughters into marriage.”* (young woman 15–24, FGD, Yumbe)

For FGM, money came up mainly as the cost of ceremonies, a secondary theme. The strands partly diverge (discordance): economic reasoning dominated the child marriage discussions, yet in the survey, norm perceptions explained more of the choice than economic position for both practices. The difference in who was interviewed for each practice may contribute to this gap.

### H4 (exploratory): where private dissent lives

H4 was not supported; the results ran in the opposite direction. We expected more hidden dissent for FGM, because coordination norms can persist despite private opposition. Instead, hidden dissent (opposing the practice for one’s own daughter while believing the community expects it to continue) was more common for child marriage (8.9%) than for FGM (4.9%; adjusted p < 0.001; the adjusted model excludes Kween and Tororo, where no respondent fit this pattern). When hidden dissent was defined using the descriptive norm instead (opposing the practice while believing most parents would go ahead), the arms were similar: about 15% in each. One possible explanation, offered after the fact and not tested here, is that when opposing a practice is costly, private opinion moves into line with the perceived norm.

The transcripts are consistent with this account (expansion). Opposing child marriage costs little, so people can disagree privately even when they think others expect the practice. Opposing FGM is costly, so where cutting is expected, private opinion tends to follow. This account remains post hoc: the transcripts were not collected to test it.

### Where the practices meet

Three qualitative findings fall outside the hypotheses. First, in Yumbe, child marriage took on social enforcement: once bride wealth had been displayed, clan elders treated the marriage agreement as binding, so each family’s decision was tied to the next.

> *“The clan leaders and other clansmen say that wealth that they have seen with their own eyes cannot be allowed to return and therefore in exchange for it, the underage girl would have to go into the marriage.”* (women 25–49, FGD, Yumbe)

Yumbe, in other words, shows what child marriage looks like when a normative layer forms on top of the economics: enforcement appears, and with it pressure that resembles the FGM pattern.

Second, Amudat informants linked cutting to early marriage: girls are cut at younger ages to evade the law, suitors reserve girls before they are cut, and marriage follows recovery (*“It is FGM that causes early marriage,”* local council chairperson, IDI). In that district, the two practices form one pathway. Third, both sets of transcripts described gaps in enforcing the law. For FGM, the practice has gone underground, families cross the border to evade the law, and girls are cut at younger ages; for child marriage, customary fines replace legal action, and families negotiate among themselves. Table 5 summarizes the survey and qualitative findings by hypothesis.

**Table 5.** Summary joint display: survey and qualitative findings by hypothesis.

| **Construct** | **FGM (survey → transcripts)** | **Child marriage (survey → transcripts)** | **Fit** |
|---|---|---|---|
| Descriptive-norm coupling (H1) | +31.8 pp → cohort cutting seasons, clan duties, peer self-referral | +9.9 pp → household autonomy; girl-initiated unions | Confirmation and expansion |
| Costs of abandoning (H2) | Exclusion +11.8 pp → barred from milking/granary, “failed family” | No social cost → “nothing happens”; only dowry forgone | Confirmation |
| Marriageability (H2) | +5.8 pp → bride price tiered (20 vs 4 cattle); precondition for marriage | Girl-level timing (“second hand”) | Expansion: the same item means different things for the two practices |
| Economic drivers (H3) | Shapley 0.05 → ceremony costs (secondary) | Shapley 0.11; poverty −3.1 pp → bride price, debts, school costs | Partial discordance: money dominated child marriage discussions, but norms explained more in the survey |
| Hidden dissent (H4) | Less dissent under pro-practice norm | More dissent under pro-practice norm | Expansion: post hoc account of an unexpected survey result |
| Law (outside hypotheses) | Underground practice, cross-border evasion, falling cutting ages | Customary fines replace law; families negotiate | Qualitative only: enforcement gaps for both |

*Notes. pp = percentage points (adjusted differences from Tables 2 and 3); Shapley values (shares of pseudo-R<sup>2</sup>) are from Table 4. Fit follows Fetters et al. [38]: confirmation (the strands agree), expansion (the strands address different or complementary aspects of the same phenomenon), or discordance (the strands disagree). Fit judgments are by a single analyst, and the transcript corpus differs between practices. Quotes and sources are in the Results text.*

## Discussion

Measured with the same tools in the same districts, both practices are normative, but in different ways. FGM, as Mackie [14] describes, depends on coordinated expectations in the marriage market, is enforced by costs such as exclusion, and is organized in cohorts and clans. Child marriage looks more like a household decision shaped by poverty and bride price, under less social pressure, although beliefs about others still explained more of the choice than economic position did. Yumbe is the exception: where clan elders enforce bride-wealth agreements, child marriage takes on the social pressure seen for FGM.

### What kind of norm holds FGM?

Two refinements matter for theory. First, the difference between the practices is clearest for perceptions about what others would do, and weaker for perceptions about what others expect or how common the practice is. This supports Bicchieri’s [10] claim that behavior follows expectations about relevant others in decisions, not population statistics. It also helps interpret Efferson et al. [17], who studied cutting across many communities in Sudan. A strict coordination model predicts that cutting should be almost all-or-nothing within a community: if every family’s choice depends on what other families do, a community should settle near “almost all girls cut” or “almost none,” with few in between. Efferson and colleagues measured how common cutting was in each community and did not find this sharp split: communities sat at many different levels in between. That is what we mean by the practice “failing” the community-level test. Our result suggests why a practice can fail that test and still work as a convention: the coordination that matters may run not across a whole community but within a family’s beliefs about what specific others (kin, neighbors, and cutting cohorts) would do. Second, a stated opinion on ending a practice and a concrete decision about one’s daughter are different outcomes that respond to different expectations; they should not be treated as interchangeable in measurement or program objectives. Analyses of the same baseline that used support for abandonment as the outcome found that injunctive rather than descriptive norms were associated with support for both practices (Rodrigues F, unpublished doctoral dissertation, 2026); one possible reading is that stated opinions and concrete decisions respond to different expectations.

A rival explanation is false consensus: supporters of a practice assume others do too [39]. In cross-sectional data, such a projection could produce the same pattern, especially where a practice is tied to group identity, as cutting is among the Pokot, Sabiny, and Somali, and supporters mostly belong to the group that favors it. These data cannot show whether perceptions about others shape choices or choices shape perceptions, but they show that perceptions about others and personal choices are more closely linked for FGM than for child marriage. The H4 account fits: where opposition is costly, opinion and expectation align; with less enforcement, child marriage allows quiet disagreement. Framing both practices simply as harmful gender norms can blur this mechanism: what our items capture is a social norm in the expectations sense (behavior held in place by what families believe specific others do and expect), and keeping social norms distinct from the broader category of gender norms matters for how they are measured and targeted [40].

### Program implications

For FGM, the results suggest coordinated abandonment strategies through public, collective efforts that change family expectations. These efforts should be organized around the units where coordination happens: clans, cohorts, and practicing communities. Exclusion was the cost of stopping named most often, so programs should protect the first families to cease FGM. Because cutting follows seasonal calendars, the period between seasons may be a useful time to work on expectations, although we did not test this. Decisions are influenced more by beliefs about local parents’ choices than by prevalence statistics, which are unlikely to change decisions, and publicizing them can be counterproductive [41].

Results favor economic tools, like supporting girls’ education through fee relief and transfers, over norm-change messaging for child marriage, with two caveats. In clans with bride-price deals (e.g., Yumbe), programs need a norms component for enforcers. In Amudat, where cutting leads to marriage, both programs must run together. Programs can also speak to the rewards of stopping, such as sparing girls the pain, bleeding, and childbirth complications that cutting can cause [42]; but because the theories we draw on hold that the penalty for breaking a norm is what keeps it in place [10,14], reward-based messages are likely to work best alongside efforts that shift what families expect of one another.

### Limitations

Six limitations remain: first, the data are cross-sectional, showing correlations between belief and choice, not causation. Second, all measures rely on self-reporting of unlawful practices; vignettes help, but under-reporting persists. Third, the FGM sample covers only five districts, limiting generalizability and statistical power; with few child marriage events, the H3 interval depended on how unstable bootstrap resamples were handled. Fourth, one data section had mislabeled FGM codes, so we verified one item and dropped the rest. Fifth, qualitative data were uneven: no usable Kween FGM interview transcripts, brief Kasese notes, a single coder with an audit trail, and asymmetry in the corpus. Sixth, each arm had different respondents, so the two vignettes could not be compared within the same person; ethnicity-adjusted models reduce, but do not remove, unmeasured differences between arms.

## Conclusion

FGM and child marriage in Uganda are driven by social forces, but different ones. FGM is a coordinated practice: families act on what they think others will do, and those who stop face exclusion. Child marriage is more closely tied to poverty, and families who refuse it face little social penalty, although beliefs about others still shape it. The common view that norms sustain both is correct, but the same solution will not work for both. Ending FGM requires changing family expectations collectively, while ending child marriage requires addressing economic pressures and offering girls options. Where one practice leads to the other, as in Amudat, combined efforts are needed.

## Data availability

The data underlying this study contain sensitive information collected from adolescents and adults about practices that are illegal in Uganda; to protect participant confidentiality, they cannot be made publicly available. De-identified data are held by the Johns Hopkins Center for Communication Programs and may be requested, subject to ethical and legal approval, from the Johns Hopkins Bloomberg School of Public Health Institutional Review Board Office.

## Acknowledgments

To Jonathan Magoola and the IDEAS team in Uganda, thank you for your hard work and commitment. To all the data collectors whose dedication made this research possible, and to every participant who generously shared their experiences: we sincerely thank you. To the UNICEF Uganda team, and especially Loy Dhikusooka: thank you.

## Supporting information

S1 Table. Robustness checks for the H1 result.

S2 Table. Full regression results for the main models.

S1 Checklist. PLOS inclusivity in global research questionnaire.

S2 Checklist. STROBE checklist for cross-sectional studies.

## References

1. UNICEF. Is an end to child marriage within reach? Latest trends and future prospects. New York: UNICEF; 2023.

2. UNICEF. Female genital mutilation: a global concern. New York: UNICEF; 2024.

3. Republic of Uganda. Constitution of the Republic of Uganda, 1995. Kampala: Government of Uganda; 1995.

4. Government of Uganda. The Prohibition of Female Genital Mutilation Act, 2010 (Act No. 5 of 2010). Kampala: Government of Uganda; 2010.

5. Uganda Bureau of Statistics. Uganda Demographic and Health Survey 2022, Volume 1. Kampala: UBOS; 2023.

6. 28 Too Many. Uganda: key findings [Internet]. 28 Too Many; 2021 Aug [cited 2026 Nov 14]. Available from: https://www.fgmcri.org/media/uploads/Country%20Research%20and%20Resources/Uganda/uganda_key_findings_report_v1_(august_2021).pdf

7. Bicchieri C, Jiang T, Lindemans JW. A social norms perspective on child marriage: the general framework. Philadelphia: UNICEF and University of Pennsylvania; 2014.

8. Mackie G, Moneti F, Shakya H, Denny E. What are social norms? How are they measured? San Diego: UNICEF and University of California, San Diego; 2015.

9. Cialdini RB, Kallgren CA, Reno RR. A focus theory of normative conduct: a theoretical refinement and reevaluation of the role of norms in human behavior. Adv Exp Soc Psychol. 1991;24:201–34. doi: 10.1016/S0065-2601(08)60330-5

10. Bicchieri C. The grammar of society: the nature and dynamics of social norms. Cambridge: Cambridge University Press; 2006. doi: 10.1017/CBO9780511616037

11. Hayford SR. Conformity and change: community effects on female genital cutting in Kenya. J Health Soc Behav. 2005;46(2):121–40. doi: 10.1177/002214650504600201

12. Shell-Duncan B, Wander K, Hernlund Y, Moreau A. Dynamics of change in the practice of female genital cutting in Senegambia: testing predictions of social convention theory. Soc Sci Med. 2011;73(8):1275–83. doi: 10.1016/j.socscimed.2011.07.022

13. Harper C, Jones N, Ghimire A, Marcus R, Kyomuhendo Bantebya G, editors. Empowering adolescent girls in developing countries: gender justice and norm change. London: Routledge; 2018. doi: 10.4324/9781315180250

14. Mackie G. Ending footbinding and infibulation: a convention account. Am Sociol Rev. 1996;61(6):999–1017. doi: 10.2307/2096305

15. Mackie G, LeJeune J. Social dynamics of abandonment of harmful practices: a new look at the theory. Florence: UNICEF Innocenti Research Center; 2009. Innocenti Working Paper No. 2009-06.

16. Bicchieri C. Norms in the wild: how to diagnose, measure, and change social norms. New York: Oxford University Press; 2016.

17. Efferson C, Vogt S, Elhadi A, El Fadil Ahmed H, Fehr E. Female genital cutting is not a social coordination norm. Science. 2015;349(6255):1446–7. doi: 10.1126/science.aaa7978

18. Vogt S, Mohmmed Zaid NA, El Fadil Ahmed H, Fehr E, Efferson C. Changing cultural attitudes toward female genital cutting. Nature. 2016;538(7626):506–9. doi: 10.1038/nature20100

19. Wodon Q, Male C, Nayihouba A, Onagoruwa A, Savadogo A, Yedan A, et al. Economic impacts of child marriage: global synthesis report. Washington (DC): World Bank and ICRW; 2017.

20. Psaki SR, Melnikas AJ, Haque E, Saul G, Misunas C, Patel SK, et al. What are the drivers of child marriage? A conceptual framework to guide policies and programs. J Adolesc Health. 2021;69(6):S13–22. doi: 10.1016/j.jadohealth.2021.09.001

21. Malhotra A, Elnakib S. 20 years of the evidence base on what works to prevent child marriage: a systematic review. J Adolesc Health. 2021;68(5):847–62. doi: 10.1016/j.jadohealth.2020.11.017

22. Erulkar AS, Muthengi E. Evaluation of Berhane Hewan: a program to delay child marriage in rural Ethiopia. Int Perspect Sex Reprod Health. 2009;35(1):6–14. doi: 10.1363/3500609

23. Baird S, McIntosh C, Özler B. Cash or condition? Evidence from a cash transfer experiment. Q J Econ. 2011;126(4):1709–53. doi: 10.1093/qje/qjr032

24. Cloward K. When norms collide: local responses to activism against female genital mutilation and early marriage. New York: Oxford University Press; 2016. doi: 10.1093/acprof:oso/9780190274917.001.0001

25. Lapinski MK, Rimal RN. An explication of social norms. Commun Theory. 2005;15(2):127–47. doi: 10.1111/j.1468-2885.2005.tb00329.x

26. Cislaghi B, Heise L. Measuring gender-related social norms: learning report 1. London: Learning Group on Social Norms and Gender-related Harmful Practices, London School of Hygiene & Tropical Medicine; 2016.

27. Legros S, Cislaghi B. Mapping the social-norms literature: an overview of reviews. Perspect Psychol Sci. 2020;15(1):62–80. doi: 10.1177/1745691619866455

28. Krumpal I. Determinants of social desirability bias in sensitive surveys: a literature review. Qual Quant. 2013;47(4):2025–47. doi: 10.1007/s11135-011-9640-9

29. Tankard ME, Paluck EL. Norm perception as a vehicle for social change. Soc Issues Policy Rev. 2016;10(1):181–211. doi: 10.1111/sipr.12022

30. Finch J. The vignette technique in survey research. Sociology. 1987;21(1):105–14. doi: 10.1177/0038038587021001008

31. Barter C, Renold E. The use of vignettes in qualitative research. Soc Res Update. 1999;(25).

32. Hughes R, Huby M. The application of vignettes in social and nursing research. J Adv Nurs. 2002;37(4):382–6. doi: 10.1046/j.1365-2648.2002.02100.x

33. McLeroy KR, Bibeau D, Steckler A, Glanz K. An ecological perspective on health promotion programs. Health Educ Q. 1988;15(4):351–77. doi: 10.1177/109019818801500401

34. Filmer D, Pritchett LH. Estimating wealth effects without expenditure data—or tears: an application to educational enrollments in states of India. Demography. 2001;38(1):115–32. doi: 10.1353/dem.2001.0003

35. Mood C. Logistic regression: why we cannot do what we think we can do, and what we can do about it. Eur Sociol Rev. 2010;26(1):67–82. doi: 10.1093/esr/jcp006

36. Firth D. Bias reduction of maximum likelihood estimates. Biometrika. 1993;80(1):27–38. doi: 10.1093/biomet/80.1.27

37. Heinze G, Schemper M. A solution to the problem of separation in logistic regression. Stat Med. 2002;21(16):2409–19. doi: 10.1002/sim.1047

38. Fetters MD, Curry LA, Creswell JW. Achieving integration in mixed methods designs—principles and practices. Health Serv Res. 2013;48(6 Pt 2):2134–56. doi: 10.1111/1475-6773.12117

39. Ross L, Greene D, House P. The false consensus effect: an egocentric bias in social perception and attribution processes. J Exp Soc Psychol. 1977;13(3):279–301. doi: 10.1016/0022-1031(77)90049-X

40. Cislaghi B, Heise L. Gender norms and social norms: differences, similarities and why they matter in prevention science. Sociol Health Illn. 2020;42(2):407–22. doi: 10.1111/1467-9566.13008

41. Cislaghi B, Heise L. Theory and practice of social norms interventions: eight common pitfalls. Global Health. 2018;14(1):83. doi: 10.1186/s12992-018-0398-x

42. World Health Organization. Female genital mutilation [fact sheet]. Geneva: World Health Organization; 2025 Jan 31 [cited 2026 Nov 14]. Available from: https://www.who.int/news-room/fact-sheets/detail/female-genital-mutilation

